# Decentralised development and evaluation of machine learning models for estimating cardiovascular risk in 23 million individuals using nationwide health registers from four European countries

**DOI:** 10.64898/2026.12.20.26371059

**Authors:** Adrian G. Zucco, Rachel Bedenis Forster, Arti Rawat, Madeleine Gorman-Asal, Tibor V. Varga, Alexandros Katsiferis, Christina Hilmarsen, Julien Bezin, Emanuele Di Angelantonio, Markus Perola, Naja Hulvej Rod, Andrea Ganna, Gayo Diallo, Anna-Leena Vuorinen

**Author notes:** These authors contributed equally to this work (Adrian G. Zucco, Rachel Bedenis Forster, Arti Rawat, Anna-Leena Vuorinen).

## Abstract

**Objectives:** To estimate the individual and population-level 5-year risk of incident cardiovascular disease (CVD) from nationwide registers in four European countries using decentralised machine learning, and to evaluate discrimination, calibration, and transportability across countries and subgroups.

**Design:** Population-based cohort study.

**Setting:** Decentralised model development within countries and validation across countries using national health registers from Denmark, Finland, Norway, and France.

**Participants:** 23,717,064 individuals aged 18–85 years residing in Denmark (18%), Finland (17%), France (50%), and Norway (15%) in 2010.

**Main outcome measures:** First fatal or non-fatal ischaemic heart disease or stroke (excluding haemorrhagic stroke) during 2014-2018, predicted from inpatient diagnoses and dispensed medications recorded during 2010-2013. Performance was assessed with the area under the receiver operating characteristic curve (ROC-AUC), the area under the precision-recall curve, and calibration, overall and by age and sex.

**Results:** Incident CVD rates per 1000 person-years were 8.48 in Denmark, 9.90 in Finland, 5.02 in France, and 9.92 in Norway. Final machine learning models used 25 predictors that ranked highly in all four countries, including dispensed medications for cardiometabolic, inflammatory, and mental health conditions. These models outperformed logistic regression based on age and sex, with gains up to 10.6 percentage points in ROC-AUC at ages 75-85 years, whereas gains over models with registry proxies for traditional risk factors were modest. An ensemble of the four country-specific models achieved ROC-AUCs of 0.828 (95% CI 0.826 to 0.831) in Denmark, 0.869 (0.867 to 0.871) in Finland, 0.829 (0.827 to 0.830) in France, and 0.860 (0.858 to 0.862) in Norway, and mitigated the loss of performance when single-country models were transferred across borders. Calibration slopes (0.965, 1.37, 0.536, and 1.28, respectively) indicated variable calibration.

**Conclusions:** Decentralised machine learning models based on nationwide registers estimated 5-year CVD risk with good discrimination across four European countries while keeping individual-level data within national borders. As a pilot use case for the European Health Data Space, this approach could support population-level cardiovascular risk estimation, although calibration should be assessed locally.

## Introduction

Cardiovascular disease (CVD) remains the leading cause of mortality and disability worldwide [1], posing a persistent challenge to health systems across Europe [2]. Its aetiology is complex and multifactorial, arising from genetic, behavioural, psychological, and socioeconomic factors, as well as environmental exposures [3]. Although CVD usually manifests later in life, it is often preceded by the gradual accumulation of metabolic and inflammatory comorbidities [4]. Estimation of CVD risk primarily relies on established risk calculators used in clinical decision making, such as SCORE2 [5] and QRISK3 [6], to identify individuals for preventive interventions. These models incorporate a set of traditional predictors, including age, sex, smoking status, history of diabetes, family history of CVD and clinic-based measurements such as blood pressure and cholesterol [7,8]. However, these clinical measurements are rarely available for secondary use outside the clinic or dedicated studies, which limits the scalability of these models for population-level risk estimation, public health surveillance, and health-care planning.

Furthermore, risk prediction tools have generally relied on risk factors measured at a single point in time, which may fail to capture the cumulative burden of prior health events. Notably, a substantial proportion of individuals who develop CVD are not identified as high-risk by traditional risk factors alone [9]. This motivates the search for novel predictors in the health histories captured by routinely collected data. Recent evidence suggests that incorporating a broader range of predictors through machine learning (ML) can improve the discriminative performance of risk estimations by up to 12% compared with traditional models [7,10–14]. ML models provide a powerful framework for identifying novel risk factors and complex interactions in the data that linear and additive models do not estimate unless explicitly defined. However, poor transparency, computational cost, and limited generalisability remain concerns [7]. Many existing models are also trained on specific cohorts that may suffer from selection bias, potentially excluding hard-to-reach populations and raising concerns regarding algorithmic fairness [15].

To address these limitations, we estimated individual and population risk of incident CVD using nationwide register data comprising 23 million individuals from Denmark, Finland, France, and Norway. By analysing data within countries and pooling models and estimates across national borders, we implemented a decentralised analysis framework that preserves individual-level privacy and is compatible with the European Health Data Space [16]. We demonstrate how machine learning models for estimating 5-year risk of incident CVD can uncover novel disease predictors and provide a robust tool to inform public health strategy at the population level. This study is positioned as a population health application rather than a clinical decision-support tool, and model performance is interpreted accordingly.

## Methods

### Study population

We included individuals aged 18–85 years recorded in national registers between 1 January 2010 and 31 December 2018 across four European countries: Denmark, Finland, France, and Norway. The study cohorts encompassed the entire adult populations of the three Nordic countries and a random sample of one third of the French national health database (SNDS) [17] (Supplementary Figure 1). Subject to national data availability, individuals were excluded if they had emigrated prior to the study period or if they held temporary or unregistered personal identification numbers. We also applied an upper age limit of 85 years because the coverage of several national registries declines beyond this age as people transition into institutional care.

The sample from France was limited to individuals in the General Health Insurance Scheme (*Régime Général*), which covers approximately 75% of the French population and primarily includes salaried employees and their dependants. In France, we considered individuals who had at least one healthcare reimbursement in 2010, restricting the cohort to people with active system affiliation to reduce the risk of missing outcomes. Furthermore, this cohort was restricted to individuals born from singleton pregnancies, because multiple births could not be identified reliably in the available hospital data. To comply with authorisation from the French Data Protection Supervisory Authority (CNIL) and data minimisation requirements, a random sample of approximately 12 million was drawn without replacement from roughly 36 million eligible people, independently of exposure, outcome, and covariate status.

In all countries, the linked dataset combined demographic characteristics (age and sex) with inpatient healthcare records and prescribed and dispensed medications across follow-up. The study was conducted as part of a pilot use case for the European Health Data Space (EHDS), using its developing infrastructure to support cross-border analysis of large-scale health data [18].

The overall study period spanned 1 January 2010 to 31 December 2018. This full period was used for descriptive statistics and cumulative incidence estimation. For predictive modelling analyses, we defined two sub-periods: an observation window (2010-2013), used to construct predictor features and exclude prevalent CVD cases, and a prediction window (2014-2018), over which incident CVD was ascertained as the outcome (Figure 1).

**Figure 1.**
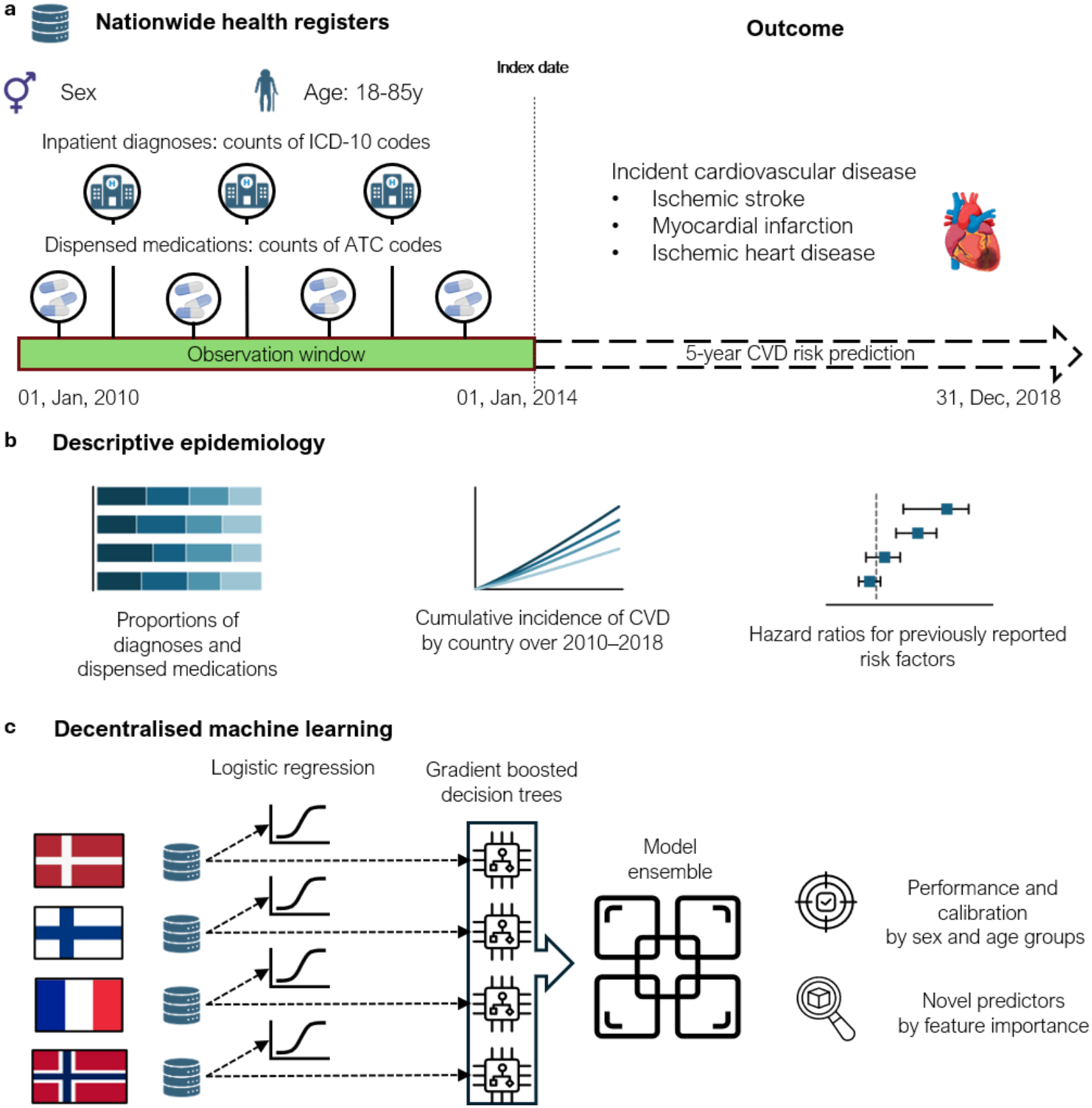
| Overview of the study design, descriptive analyses, and decentralised machine learning framework. Panel a shows the study timeline. Health register data from Denmark, Finland, France, and Norway were used to define a four-year observation window (2010-2013) in which predictor variables were derived from demographics, inpatient diagnoses, and dispensed medications. These predictors were then used to estimate 5-year risk of incident cardiovascular disease during 2014-2018. Panel b shows the descriptive analyses conducted within each country before model development. The proportion of diagnoses contributing to the composite outcome was compared across countries to assess heterogeneity in coding practice; cumulative incidence and crude incidence rates were estimated from 2010 to 2018; and Cox proportional hazards models were fitted to estimate hazard ratios for registry-based proxy risk factors. Panel c shows the decentralised analysis workflow. Individual-level data remained within country-specific secure environments, where logistic regression and gradient boosted decision tree models were trained locally. Country-specific models were then combined into an ensemble and evaluated for discrimination and calibration by relevant subgroup. Novel predictors were identified from feature importance.

### Cardiovascular disease outcomes

The primary outcome was a composite CVD endpoint defined as the first fatal or non-fatal occurrence of ischaemic heart disease (including angina and myocardial infarction) or stroke, excluding haemorrhagic stroke. Haemorrhagic stroke was excluded because its predominantly non-atherosclerotic aetiology differs from the atherosclerotic events targeted by the model. These conditions were identified with International Classification of Diseases, 10th Revision (ICD-10) codes I20-I25, I63, and I64 (Supplementary Table 1). Because clinical coding practices differ across countries, we used country-specific operational definitions for each endpoint, with exclusions noted in Supplementary Table 1.

### Statistical analysis

To protect privacy, we used a decentralised analysis framework that avoided the exchange of sensitive individual-level data. Using a modified version of the Common Data Model Builder [19], analysts in each country transformed their national datasets into a standardised format. This allowed identical analysis scripts to be executed locally within secure processing environments in each country. In accordance with data protection requirements, only aggregated estimates, disclosure-checked figures, and text files based on cell counts with more than five individuals were exported.

We first calculated descriptive statistics for each national cohort, summarising baseline characteristics and follow-up time. To assess cross-national heterogeneity in coding of the composite outcome over the whole study period, we visualised the proportion of 3- and 4-digit ICD-10 codes contributing to the outcome in each country. This analysis included all individuals who met the CVD outcome criteria. Codes with a proportion below 3% in all countries were excluded for clarity.

To characterise the health histories preceding incident CVD, we described healthcare and medication patterns among individuals who developed a CVD event during the prediction window (2014-2018). Specifically, we identified the top 50 medical codes (ICD-10 diagnoses and Anatomical Therapeutic Chemical (ATC) medication chapters) recorded for these individuals during the observation window (2010-2013). Only the first occurrence of each code per individual was included.

We estimated cumulative incidence as the proportion of individuals developing CVD through the full study period (2010-2018) using the Aalen-Johansen approach, separately for each country. Follow-up began on 1 January 2010 and continued until the first CVD diagnosis, death, emigration or 31 December 2018, whichever came first. We also calculated crude incidence rates per 1000 person-years for each country, overall, and stratified by sex and age group.

We then fitted cause-specific Cox proportional hazards models to describe the association between registry-based proxies for traditional CVD risk factors and incident CVD. Following Christensen et al [20], covariates included age, sex, and indicators derived from ATC and ICD-10 codes: dispensing of blood pressure-lowering, glucose-lowering, lipid-lowering, and antithrombotic drugs, and a smoking proxy defined as dispensing of prescribed smoking cessation medications or a diagnosis of, or medication for, chronic obstructive pulmonary disease (COPD; Supplementary Table 2). Country-specific hazard ratios and 95% confidence intervals were estimated mutually adjusted for all covariates. Because clinical measurements such as blood pressure or cholesterol were not available, these hazard ratios may reflect confounding by indication and national prescribing practices and should not be interpreted causally. Likewise, the smoking proxy miss smokers who quit without prescribed medication, including those using over-the-counter products, and likely captures mainly heavier or sicker smokers. These proxies were used only in the Cox models and in a comparator prediction model (described below) and were not included as features in the machine learning models. Unless stated otherwise (Figure 3), ATC codes were analysed at the third level (pharmacological subgroup) and ICD-10 codes at the 3-digit category level.

### Decentralised machine learning framework

For the 5-year CVD risk prediction models, we included individuals who were alive, resident in their country, and had no record of CVD during the 2010-2013 observation period. Models were trained to predict incident CVD occurring in the prediction window (2014-2018). The outcome was binary: individuals with a fatal or non-fatal CVD event during the prediction window were classified as cases, and all other individuals, including those who died from non-cardiovascular causes, were classified as non-cases. The predicted probabilities therefore estimate the absolute 5-year risk of CVD in the presence of competing non-cardiovascular mortality. Within each country, data were randomly split into training (70%), validation (15%), and test (15%) sets.

We fitted models of increasing complexity to quantify the predictive value of additional information and model architecture. As a baseline, we fitted a logistic regression (LR) model using only age and sex. We then fitted an LR model and trained a gradient boosted decision tree (GBDT) model using age, sex, and the proxy risk indicators described above, as a comparator for a traditional-style prediction model.

Finally, we trained GBDT models on an expanded feature set comprising the counts of each dispensed medication and inpatient diagnosis during the observation period, together with the total counts of medications and diagnoses. During preprocessing, we excluded features with a prevalence below 1% and features showing high collinearity (Spearman correlation coefficient >0.7), retaining the feature with the lowest overall correlation with the remaining predictors.

The GBDT models were trained using cross-entropy loss. Hyperparameters were tuned to minimise the Brier score, a proper scoring rule that encourages well-calibrated probabilistic predictions [21]. We used a racing approach for hyperparameter search, which iteratively discarded combinations that did not improve performance according to repeated measures analysis of variance models [22]. Because of memory constraints, hyperparameter tuning for the full feature datasets was conducted only in Denmark and France (Supplementary Table 4). The optimal parameters from Denmark were then applied in Finland and Norway. In France, because of the larger cohort size, training and initial hyperparameter optimisation were performed in a secure Spark-based distributed computing environment.

For the final model, we assessed feature importance within each country using the gain-based importance of the gradient-boosted model trained on all features, i.e., the total reduction in the training loss attributable to splits on each feature. We then defined a common global feature set by identifying variables ranked in the top 20% of importance in all four countries. Using this shared feature set, we trained final national models and evaluated them on the local test data. To obtain a cross-national estimate, the trained country-specific models were shared, and each model was evaluated on local test data in every country. We then constructed an ensemble by averaging the predicted probabilities from the four country-specific models for each individual.

Model performance was evaluated using the area under the receiver operating characteristic curve (ROC-AUC), the area under the precision-recall curve (PR-AUC), and the scaled Brier score, which accounts for the varying prevalence of CVD in each country [23]. We derived non-parametric 95% confidence intervals using 1000 bootstrap iterations. Algorithmic fairness was assessed by examining discrimination and calibration (slope, intercept and R2 from binned observed vs predicted risk) across sex and age groups. Predictors were counts of recorded diagnoses and dispensed medications, so no predictor values were missing; the absence of a record was interpreted as the absence of the diagnosis or medication.

Minimum sample size requirements for model development were assessed following the criteria of Riley et al [24]. Assuming 25 candidate predictor parameters, a uniform shrinkage factor of 0.90, and a maximum absolute difference of 0.05 between apparent and adjusted Cox-Snell R^2^, the minimum required sample size ranged from 2,141 individuals (103 events) in Finland to 5,181 individuals (128 events) in France. All four cohorts exceeded these requirements by more than 1,200-fold (Supplementary Table 6).

All analyses were performed in R version 4.5.2 [25]. GBDT models were implemented with LightGBM [26] within the tidymodels framework [27], and sample size calculations used the pmsampsize package [28]. The study is reported following the TRIPOD+AI statement (Supplementary TRIPOD+AI checklist).

### Patient and public involvement

Patients and the public were not involved in the design, conduct, reporting, or dissemination plans of this research. This study involved the secondary use of pseudonymized health register data, accessed within the European Health Data Space pilot, which did not include a patient involvement component.

## Results

A total of 23,717,064 individuals aged 18–85 years met the inclusion criteria between 2010 and 2018 across Denmark (n=4,189,421), Finland (n=4,145,550), France (n=11,744,558), and Norway (n=3,637,535) (Table 1). Compared with the full population cohorts from the Nordic countries, the French sample differed in sex, age, and outcome distributions.

**Table 1.** | Baseline characteristics of participants from Denmark, Finland, France, and Norway. “CVD”, “Emigration”, “Death” and “Follow-up” refer to the whole study period (2010-2018). Data on emigration were not available in the French SNDS hence it is not reported.

|  | *Denmark* |  | *Finland* |  | *France* |  | *Norway* |  |
|  | All | CVD | All | CVD | All | CVD | All | CVD |
|---|---|---|---|---|---|---|---|---|
| *Total* | 4,189,421 | 291,811 | 4,145,550 | 350,423 | 11,744,558 | 516,612 | 3,637,535 | 298,498 |
| *Sex, women, n (%)* | 2,113,540 (50.4) | 113,089 (38.8) | 2,108,611 (50.9) | 140,125 (40.0) | 6,327,682 (53.9) | 178,052<br>(34.5) | 1,813,246 (49.8) | 110,028 (36.9) |
| *Age, years, mean (SD)* | 47.89 (17.1) | 65.24 (12.3) | 48.5 (17.6) | 68.8 (11.3) | 46.95 (17.3) | 63.99 (12.9) | 46.74 (17.2) | 66.07 (12.3) |
| *18-44, n (%)* | 1,919,693 (45.8) | 20,423 (7.0) | 1,803,723 (43.5) | 11,619<br>(3.3) | 5,612,311 (47.8) | 41,387<br>(8.0) | 1,782,765 (49.0) | 17,928 (6.0) |
| *45-64, n (%)* | 1,483,679 (35.4) | 111,102 (38.1) | 1,540,070 (37.1) | 110,944 (31.7) | 4,046,778 (34.5) | 215,533 (41.7) | 1,239,821 (34.1) | 112,935 (37.8) |
| *65-74, n (%)* | 512,998 (12.2) | 87,922 (30.1) | 483,316 (11.7) | 103,455 (29.5) | 1,159,629 (9.9) | 128,590 (24.9) | 372,108 (10.2) | 82,351 (27.6) |
| *75-85, n (%)* | 273,051 (6.5) | 72,364 (24.8) | 318,441 (7.7) | 124,405 (35.5) | 925,840 (7.9) | 131,102 (25.4) | 242,841 (6.7) | 85,284 (28.6) |
| *Emigration, n (%)* | 144,875 (3.5) | 1,548 (0.5) | 45,599 (1.1) | 253 (0.1) | - | - | 104,845 (2.9) | 1,506 (0.5) |
| *Death, n (%)* | 363,214 (8.7) | 103,095 (35.3) | 473,627 (11.4) | 181,224 (51.7) | 859,111 (7.3) | 109,534 (21.2) | 423,541 (11.6) | 139,418 (46.7) |
| *Total follow-up, years, mean (SD)* | 8.2 (2.1) |  | 8.3 (1.9) |  | 8.5 (2.1) |  | 8.2 (2.1) |  |
| *Time to CVD event, years, mean (SD)* | 4.0 (2.6) |  | 4.1 (2.7) |  | 4.5 (3.2) |  | 3.9 (2.8) |  |

During the full study period from 1 January 2010 to 31 December 2018, crude incidence rates increased steeply as the cohorts aged and were consistently higher in men across all countries (Supplementary Table 3). Cumulative incidence was highest in Finland, followed by Norway and Denmark, and was markedly lower in France (Figure 2). Although Finland and Norway showed similar trajectories early in follow-up, country-level differences became more apparent over time.

**Figure 2.**
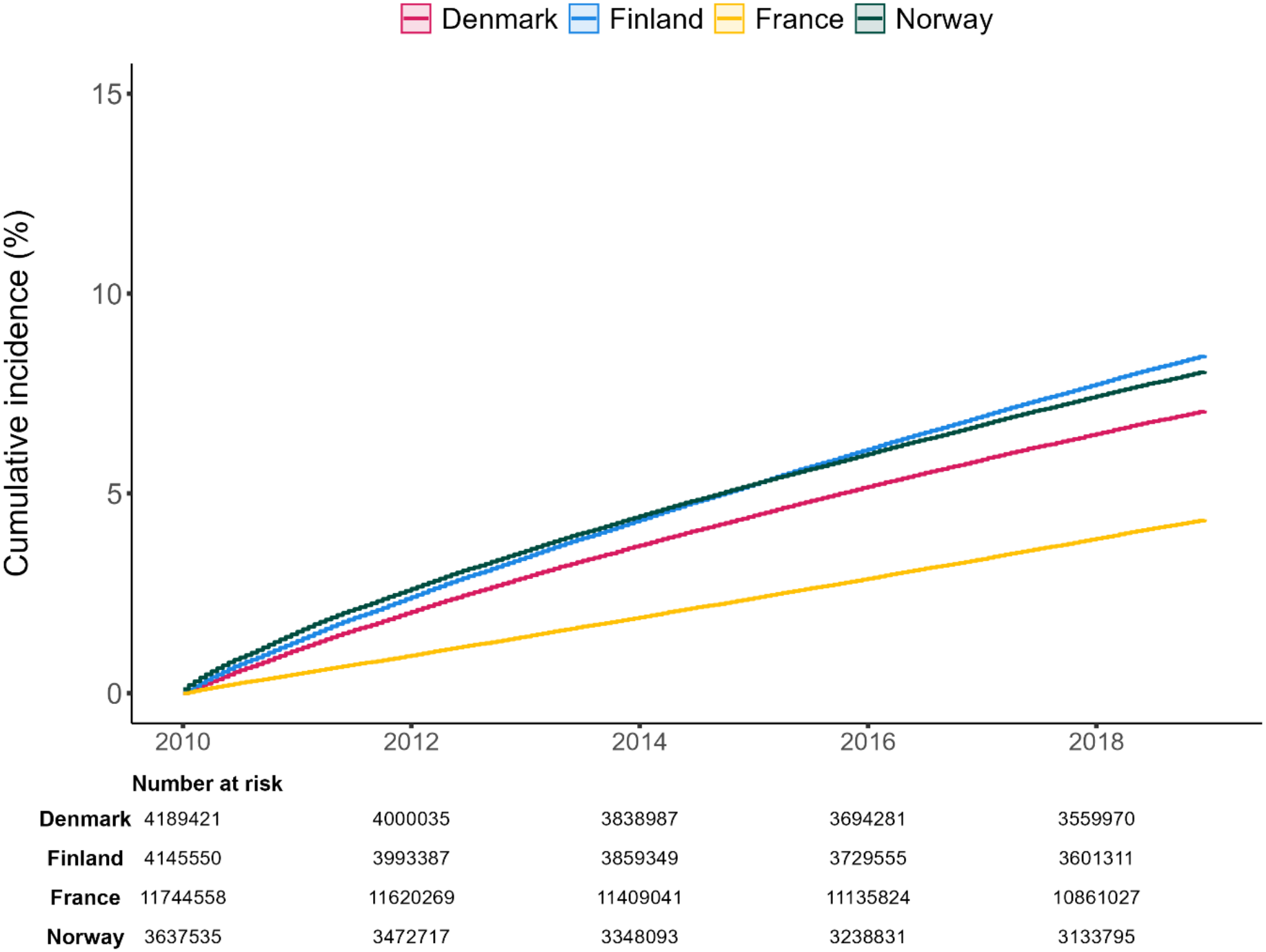
| Cumulative incidence of cardiovascular disease across the four national cohorts. Aalen-Johansen cumulative incidence from 1 January 2010 to 31 December 2018 for the CVD endpoint defined as the first occurrence of ischaemic heart disease or stroke, excluding haemorrhagic stroke.

Analysis of the composite CVD outcome through the whole study period revealed both shared patterns and notable national variation (Figure 3). At the 3-digit level, codes I20 (angina), I21 (acute myocardial infarction), I25 (chronic ischaemic heart disease), and I63 (ischaemic stroke) each accounted for approximately 20-30% of outcome events in most countries. Finland was a notable exception, with I25 representing more than 40% of events and lower proportions of I20 and I21 than in the other countries. Denmark showed a higher proportion of I64 (unspecified stroke) diagnoses.

**Figure 3.**
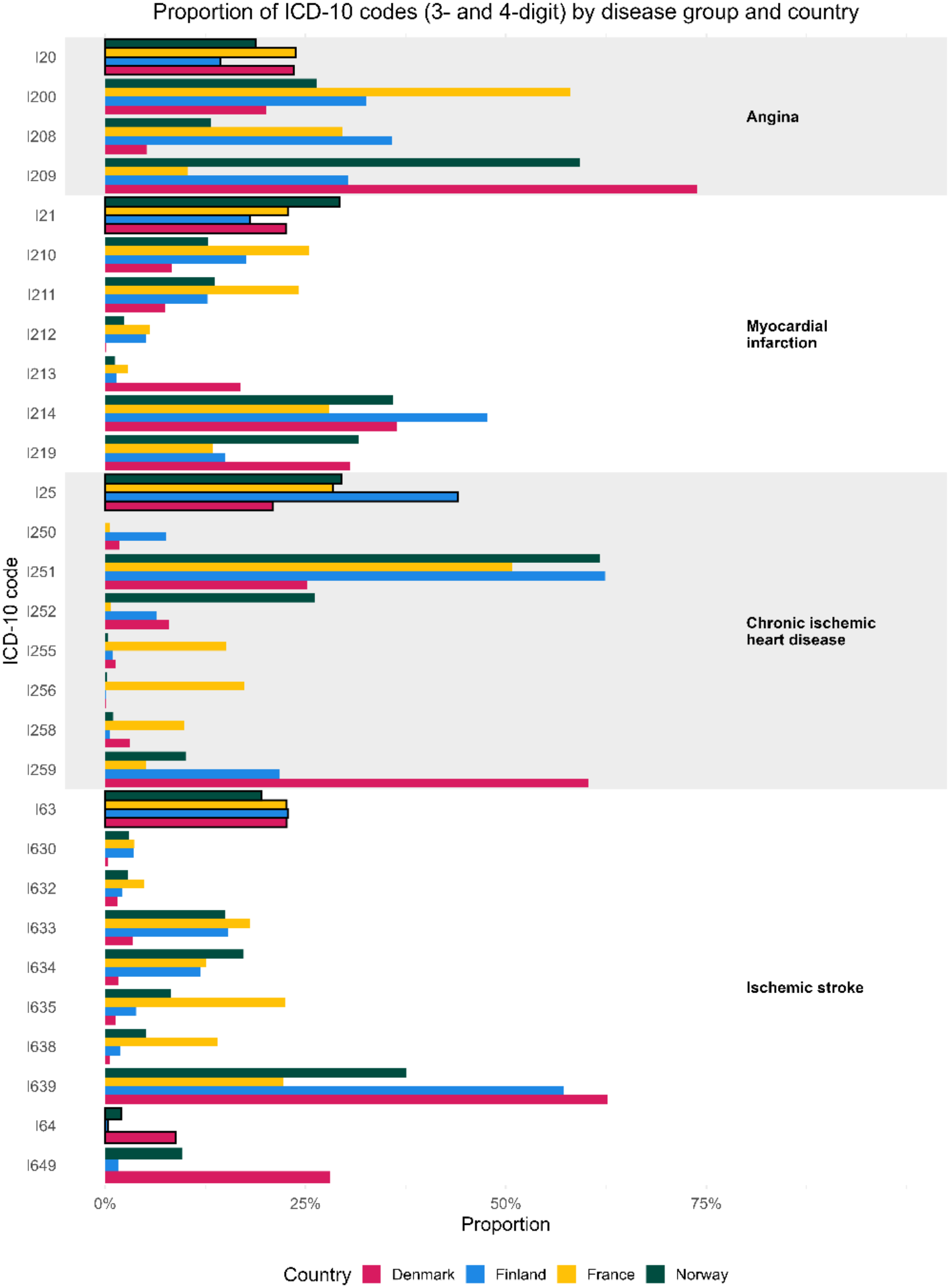
| Distribution of ICD-10 codes contributing to the composite cardiovascular outcome. The figure shows the proportion of 3-digit and 4-digit ICD-10 codes among individuals who experienced the composite CVD outcome during the full study period. Codes contributing less than 3% in all countries were omitted for clarity. Thick borders denote 3-digit parent codes from which the 4-digit codes are derived. Code descriptions are given in Supplementary Table 1.

Variation was greater at the 4-digit level. France recorded the highest proportion of I200 (unstable angina), whereas Norway and Denmark relied on I209 (unspecified angina) more often. For chronic ischaemic heart disease and ischaemic stroke, the use of unspecified codes varied substantially across countries, whereas myocardial infarction coding was more consistent.

Figure 4 shows, for individuals who developed incident CVD during the prediction window, the proportion with inpatient diagnoses or dispensed medications during the observation window, grouped by ICD-10 and ATC chapter. In all countries, the highest proportion of ICD-10 diagnoses belonged to the circulatory system chapter (7% to 16%). Overall, more individuals had dispensed prescriptions than inpatient diagnoses, and dispensed medications were distributed across a broader range of ATC chapters. Cardiovascular medications were the most commonly dispensed in all countries (50% to 75%), followed by nervous system medications and anti-infectives.

**Figure 4.**
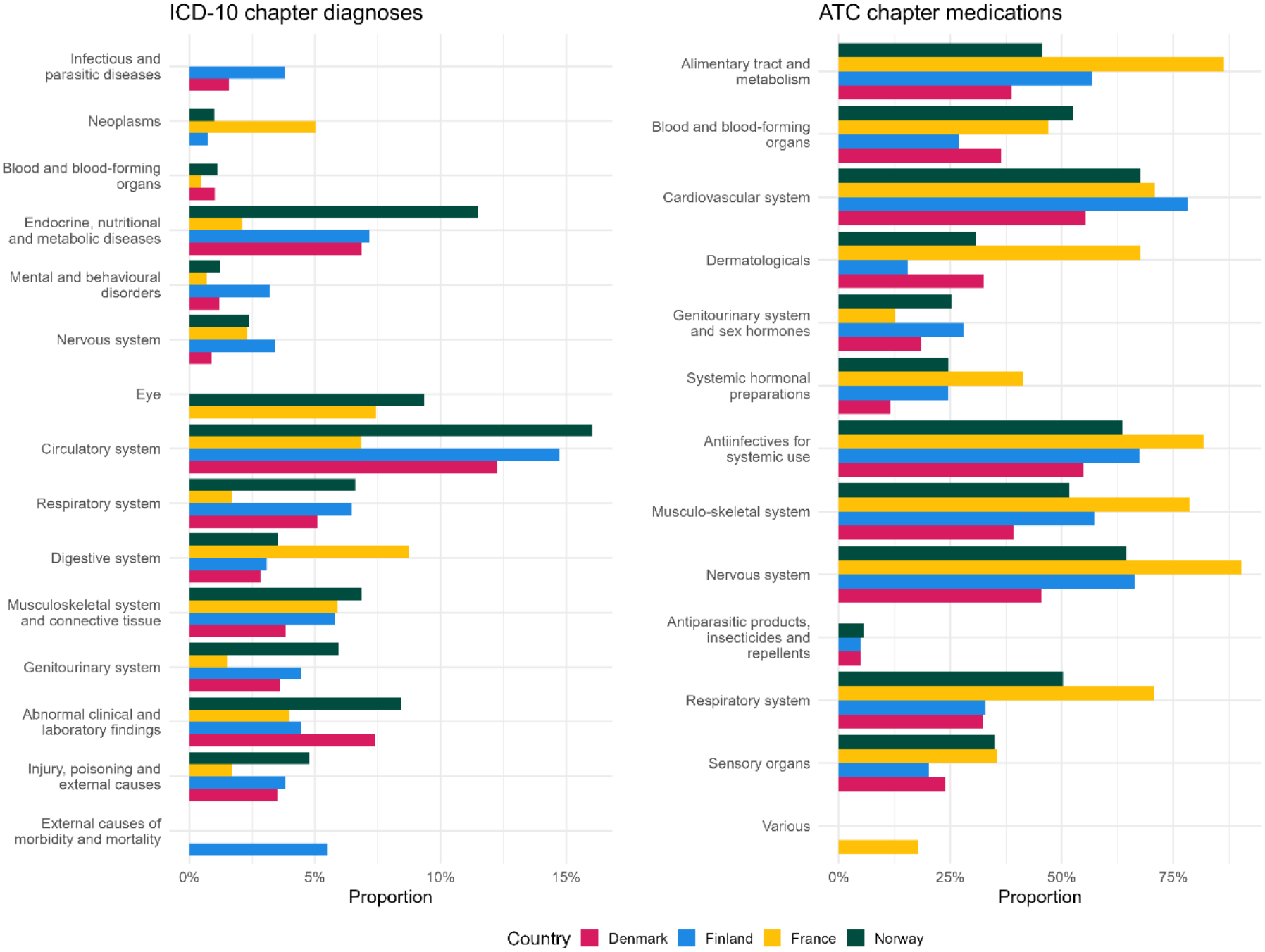
| Proportion of diagnoses and dispensed medications recorded during 2010-2013 among individuals who developed incident cardiovascular disease during 2014-2018. Bars summarise the proportion of individuals with at least one inpatient diagnosis or dispensed medication within each ICD-10 or ATC chapter during the observation period. Only chapters ranking among the 50 most frequent codes within a country are displayed. Some chapter names are abbreviated to fit in the figure but follow standard ICD-10 and ATC chapter order.

Figure 5 shows country-specific hazard ratios (HR) for sex, age, and indicator variables of traditional CVD risk factors. Male sex, older age, and dispensing of CVD-related medications was associated with higher subsequent CVD risk. Effect estimates were broadly consistent across Denmark, Finland, and Norway, whereas some associations differed in France; in particular, dispensing of lipid-lowering and blood pressure-lowering drugs was associated with a lower hazard of CVD in France. The smoking proxy (dispensing of smoking cessation medication or diagnosis of COPD) showed the greatest between-country variation.

**Figure 5.**
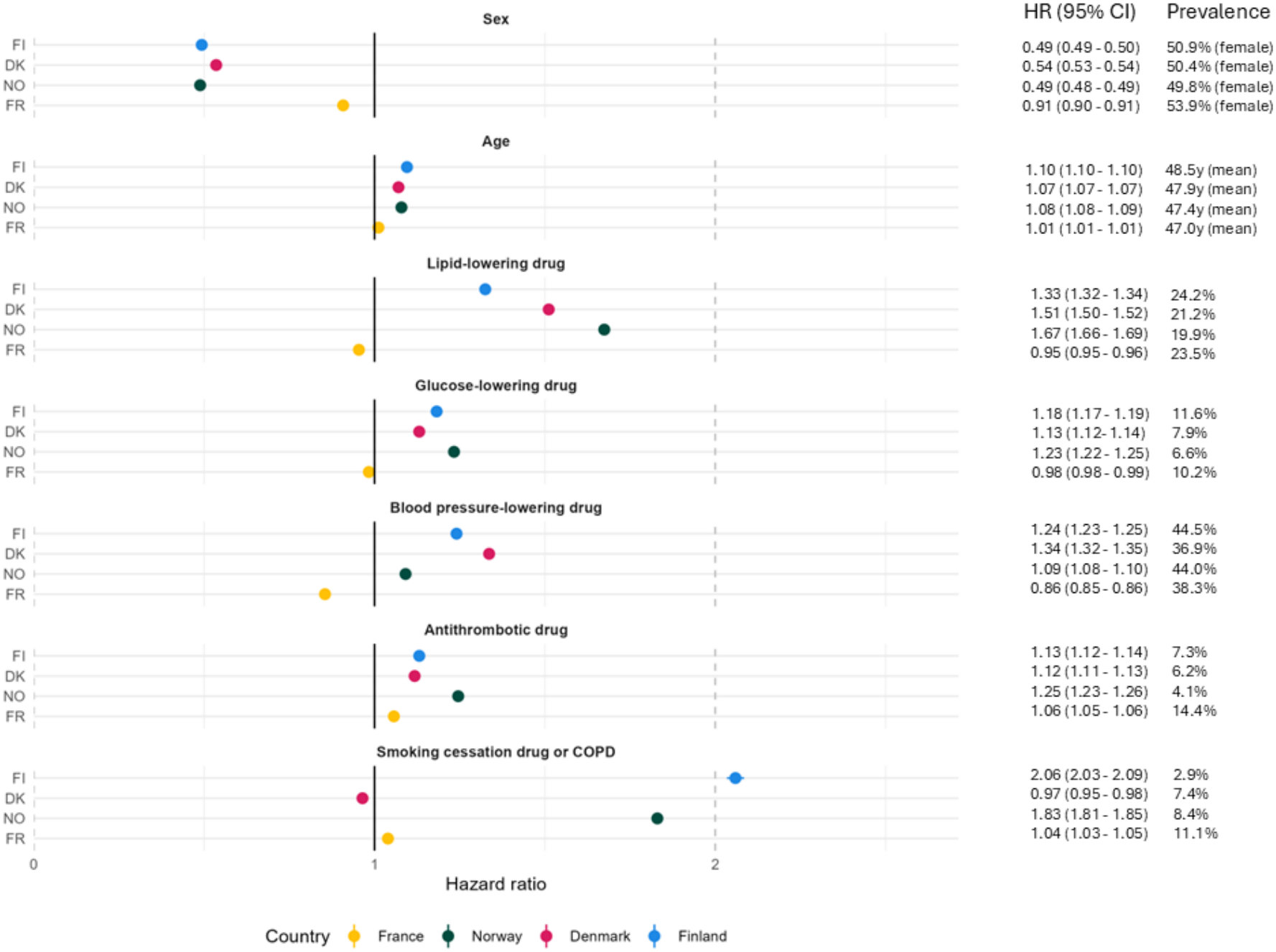
| Risk and prevalence of cardiovascular disease according to selected cardiovascular risk indicators across countries. The figure shows country-specific hazard ratios and 95% confidence intervals for sex, age, and proxy traditional risk factors, together with their prevalence in each cohort.

### Improved CVD risk estimation within age and sex groups with machine learning models

Overall discriminative performance for 5-year CVD risk improved modestly but progressively with increasing model complexity and breadth of predictors (Table 2). The baseline logistic regression model based only on age and sex showed the lowest discrimination in all four countries. Adding register-based proxies for traditional risk factors improved ROC-AUC by 0.5 to 1.9 percentage points across countries. Applying GBDT to the same risk factor variables produced further gains only in Finland (0.8 percentage points), with overlapping confidence intervals in Denmark, France and Norway.

**Table 2.** | Performance of predictive models for 5-year cardiovascular disease risk in within-country validation sets. Estimates with 95% confidence intervals. *PR-AUC = area under the precision-recall curve; ROC-AUC = area under the receiver operating characteristic curve*.

|  |  | **Denmark** |  | **Finland** |  | **France** |  | **Norway** |  |
| **Model** | **Variables** | **PR-AUC** | **ROC-AUC** | **PR-AUC** | **ROC-AUC** | **PR-AUC** | **ROC-AUC** | **PR-AUC** | **ROC-AUC** |
|---|---|---|---|---|---|---|---|---|---|
| **Logistic regression** | **Age and Sex** | 0.124 (0.120 to 0.128) | 0.804 (0.802 to 0.807) | 0.202 (0.198 to 0.207) | 0.850 (0.848 to 0.852) | 0.084 (0.083 to 0.085) | 0.805 (0.803 to 0.807) | 0.163 (0.160 to 0.167) | 0.830 (0.828 to 0.833) |
|  | **Age, Sex and register-based proxies for CVD risk factors** | 0.141 (0.138 to 0.145) | 0.819 (0.816 to 0.822) | 0.212 (0.208 to 0.217) | 0.855 (0.853 to 0.857) | 0.101 (0.099 to 0.102) | 0.824 (0.823 to 0.826) | 0.188 (0.183 to 0.193) | 0.846 (0.844 to 0.848) |
| **Gradient Boosted Decision Trees** | **Age, Sex and register-based proxies for CVD risk factors** | 0.144 (0.140 to 0.147) | 0.821 (0.818 to 0.824) | 0.232 (0.228 to 0.237) | 0.863 (0.861 to 0.865) | 0.105 (0.103 to 0.107) | 0.827 (0.825 to 0.828) | 0.192 (0.187 to 0.196) | 0.846 (0.844 to 0.849) |
|  | **Age, sex, all dispensed medications and inpatient diagnoses** | 0.174 (0.169 to 0.178) | 0.832 (0.830 to 0.835) | 0.277 (0.271 to 0.282) | 0.870 (0.868 to 0.872) | 0.099 (0.096 to 0.101) | 0.828 (0.815 to 0.831) | 0.209 (0.204 to 0.214) | 0.855 (0.852 to 0.857) |
|  | **Most important predictors across countries** | 0.162 (0.158 to 0.167) | 0.829 (0.826 to 0.831) | 0.271 (0.265 to 0.276) | 0.868 (0.866 to 0.870) | 0.123 (0.120 to 0.125) | 0.833 (0.832 to 0.835) | 0.222 (0.217 to 0.227) | 0.856 (0.854 to 0.858) |

The largest improvements came from adding all dispensed medications and inpatient diagnoses to the GBDT model. After preprocessing, these models included 578 features in Denmark, 452 in Finland, 559 in France, and 364 in Norway (Supplementary Figure 2). Compared with the GBDT model based on risk factor proxies, the full feature model improved ROC-AUC by 0.7 to 1.1 percentage points and PR-AUC by 1.7 to 4.5 percentage points in Denmark, Finland and Norway (Table 2). No performance gains were observed in France with this model. The 25-feature model based on the common set among the top 20% of predictors performed comparably to the full feature model with ROC-AUC differences of 0.3 percentage points or less.

Although overall gains were modest on the whole population, performance differed markedly between the baseline logistic regression model and the final GBDT model within age and sex strata (Figure 6). The largest gains were seen in older individuals and in men, the groups with the highest CVD incidence in all countries. In individuals aged 75-85 years, ROC-AUC increased by up to 10.6 percentage points and PR-AUC by up to 13.2 percentage points. By contrast, in those aged 18-44 years, the GBDT model underperformed logistic regression in terms of PR-AUC in all four countries although it improved ROC-AUC by 3.8 to 6.0 percentage points. Sex-stratified analyses showed consistent gains with the GBDT model in both men and women in all four countries, with ROC-AUC increases of 2.3 to 3.4 percentage points. Calibration remained acceptable across most age and sex strata (Supplementary Figure 3).

**Figure 6.**
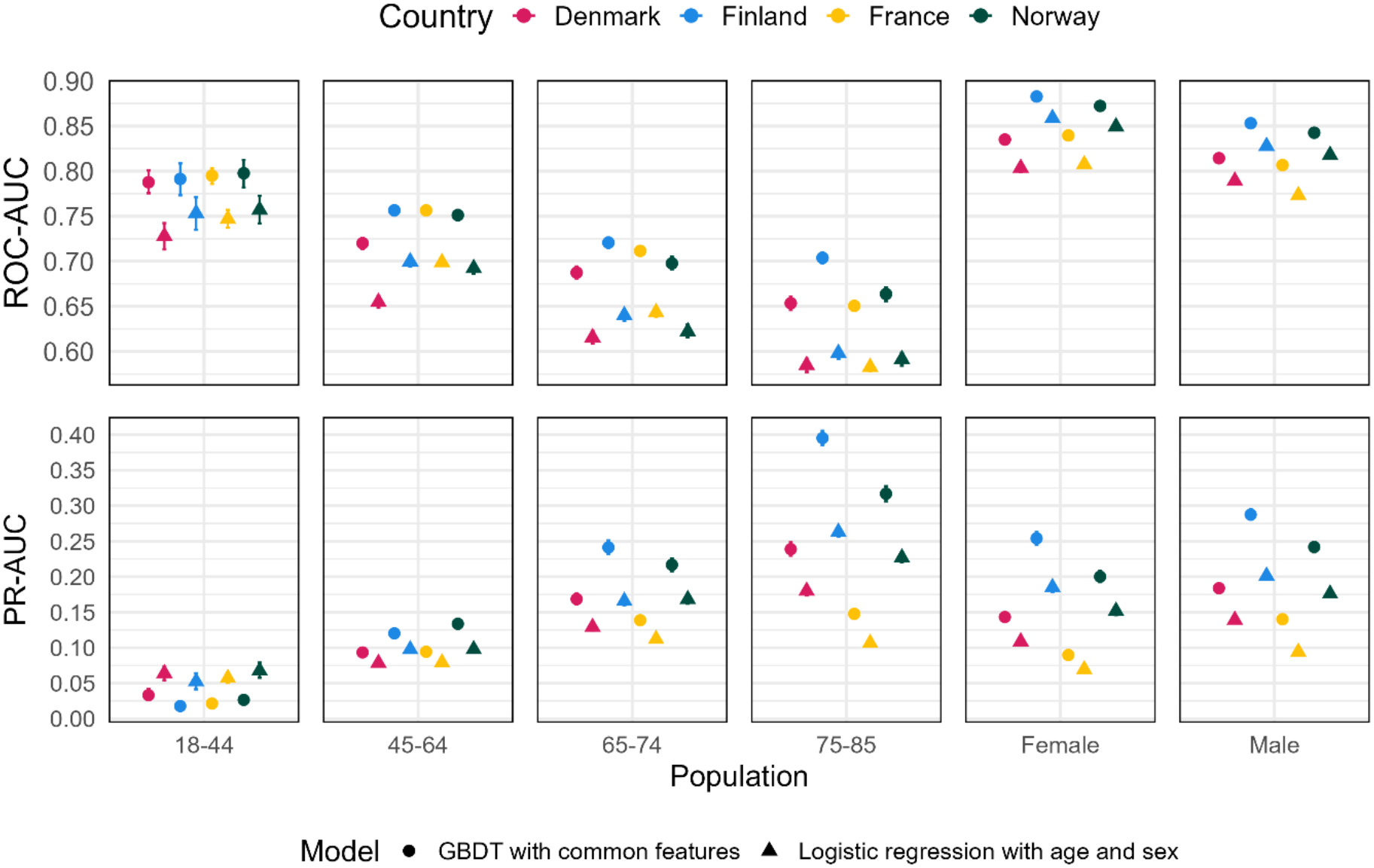
| Model performance by age group and sex across the four national cohorts. Comparison of the final 25-feature gradient boosted decision tree model against the baseline logistic regression model using only age and sex. The top row shows ROC-AUC, and the bottom row shows PR-AUC. Subpanels report performance in age groups 18-44, 45-64, 65-74, and 75-85 years, and by sex. Circular markers denote the GBDT model, and triangular markers denote logistic regression. Vertical lines show 95% confidence intervals.

### Dispensed medications as common predictors of CVD risk across countries

Among the 25 shared predictors were age, sex, and several dispensed medications for cardiometabolic disease, including cardiac vasodilators (C01D), lipid-modifying agents (C10A), beta blocking agents (C07A), and both injectable and oral antidiabetic drugs (A10A and A10B). Measures of overall disease burden and treatment intensity, specifically the total number of unique medications and inpatient diagnoses, also ranked highly across all cohorts (Figure 7).

**Figure 7.**
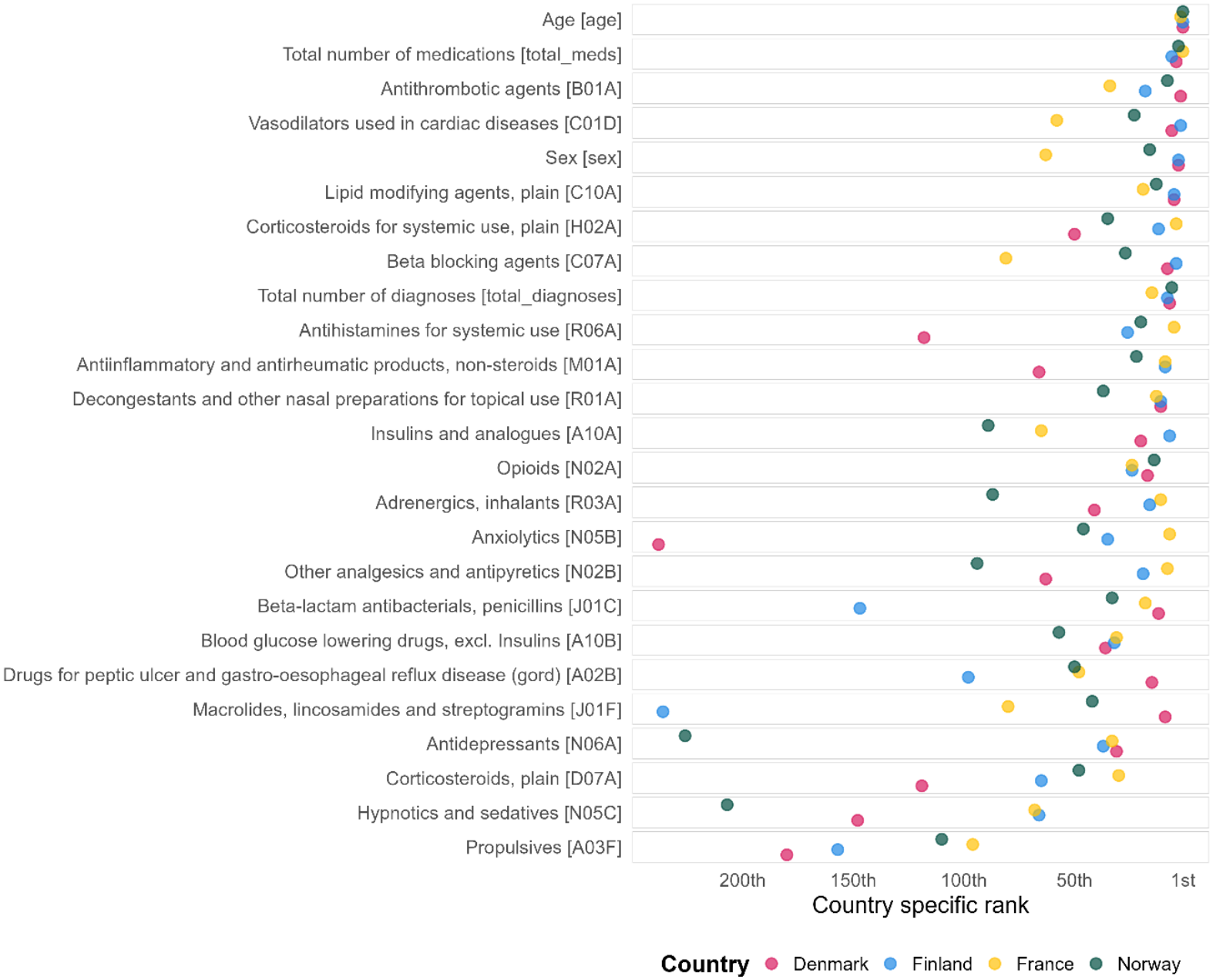
| Rank of the common top predictors across countries. Features were first ranked within each country according to importance in the country-specific GBDT models. Variables appearing in the top 20% of importance in all four countries were retained as the shared feature set shown here. Lower rank values indicate greater importance.

The data-driven approach also identified medications for inflammatory conditions, such as analgesics (N02B), non-steroidal anti-inflammatory drugs (M01A), systemic or topical corticosteroids (H02A, D07A), treatments for respiratory conditions (R01A, R03A), and antihistamines (R06A). Several predictors also reflected mental health burden, including antidepressants (N06A), anxiolytics (N05B), and hypnotics or sedatives (N05C). Other contributors included medications for gastro-oesophageal reflux (A02B), propulsives (A03F), and opioids (N02A).

### Transportability of cardiovascular risk prediction across countries

Applying models trained in one country to test data from another led to variable reductions in discrimination, but these declines were mitigated by the ensemble model (Figure 8). As expected, the best performance was usually observed when models were trained and tested within the same country, particularly in France. Performance differences among models trained in the Nordics were small but the same models had the poorest transportability to France.

**Figure 8.**
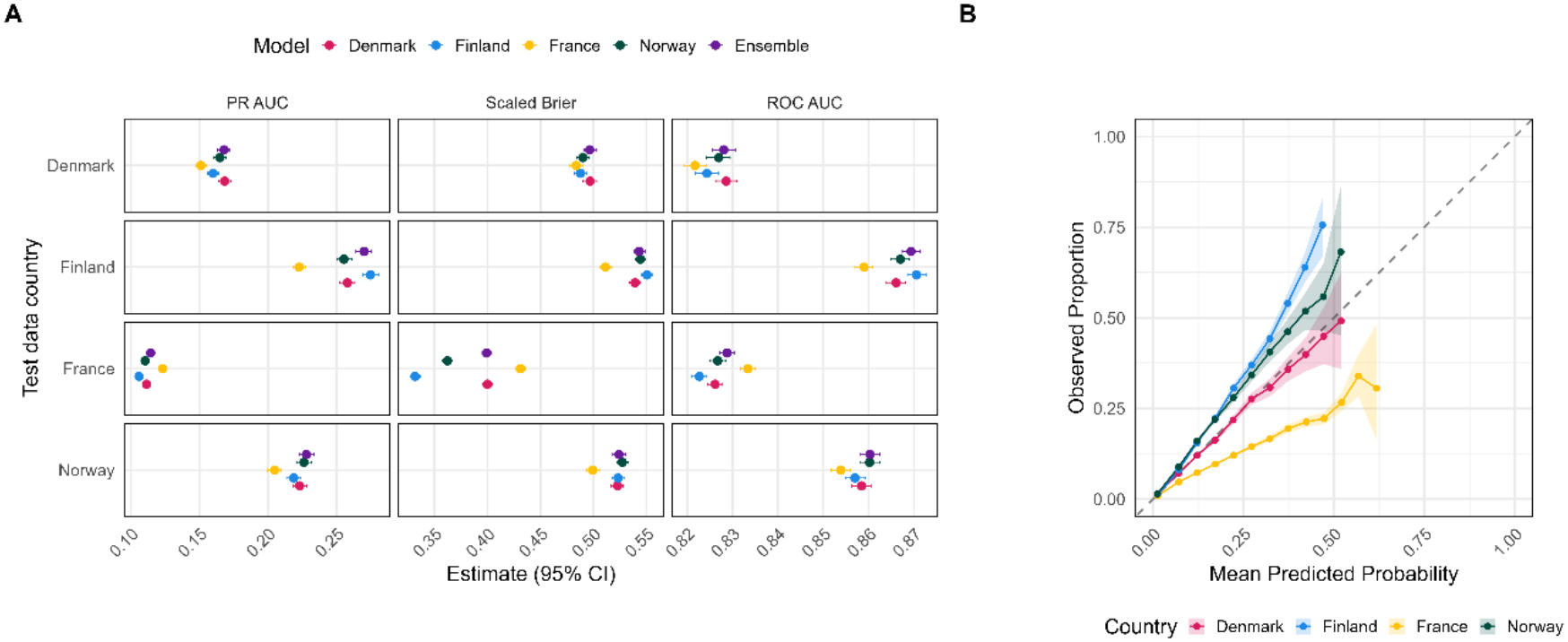
| Cross-country transportability and calibration of machine learning models for estimating 5-year cardiovascular disease risk. Panel A shows discriminative performance for country-specific GBDT models and the ensemble model when evaluated on external test cohorts. Each point is a point estimate with 95% confidence interval for a model trained in Denmark, Finland, France, Norway, or for the ensemble, evaluated on the country shown on the y-axis. Panel B shows calibration of the ensemble model by plotting the mean predicted 5-year risk against observed event proportions in the test cohorts. The dashed diagonal line indicates perfect calibration, and ribbons denote 95% confidence intervals. PR-AUC=precision-recall area under the curve; ROC-AUC=receiver operating characteristic area under the curve.

The ensemble model, which averaged the predicted probabilities of the four country-specific models, consistently ranked among the top-performing models in each country’s test set. Its scaled Brier score ranged from 0.399 in France to 0.543 in Finland (Figure 8A). However, calibration differed across countries (Figure 8B; Supplementary Table 5). Calibration intercepts were close to 0 in all cohorts (-0.007 to 0.003), so differences in calibration were mainly captured by the slope of observed on predicted risk. In the Nordic countries, calibration was acceptable overall, although slopes of 1.28 in Norway and 1.37 in Finland indicated underestimation of risk, particularly at higher predicted risk, whereas the slope of 0.965 in Denmark was close to 1. In France, the ensemble model overestimated risk more markedly (slope 0.536), with observed risks approximately half of those predicted.

## Discussion

### Principal findings

In this cross-national study of 23.7 million adults, we showed that 5-year CVD risk can be estimated from routinely collected data from national health registers, providing a scalable approach for population-level health-care planning. Risk scores from long-term cohort studies require periodic recalibration and measured clinical risk factors. By contrast, our approach can provide up-to-date estimates for the full population as register data become available for monitoring and evaluation. Using a decentralised analysis framework across Denmark, Finland, France, and Norway, we developed an ensemble machine learning model with good discrimination and acceptable calibration in the Nordic countries, without exchanging individual-level data across borders. Despite substantial differences in diagnostic coding and prescribing patterns between countries, models trained on longitudinal histories of diagnoses and dispensed medications outperformed models based only on age and sex in all countries and models that included proxies for established clinical risk factors. Averaged over the whole population, these gains were modest, reflecting the already strong baseline performance in all countries. However, improvements were considerably larger in older age groups, who carry most of the CVD burden, and smaller in younger adults, in whom cardiovascular events were rare. This highlights the value of evaluating prediction models within relevant subpopulations, rather than relying on whole-sample discrimination alone, to identify where models capturing interactions among risk factors add most value.

### Comparison with other studies

Increasing both algorithmic complexity and feature breadth improved predictive performance modestly, with gains most visible within demographic subgroups rather than in the full cohort. In particular, GBDT models outperformed baseline logistic regression models using age and sex alone and slightly improved on models based on predefined clinical proxies. Discrimination was comparable to, or higher than, that reported in register-based studies from Denmark and New Zealand using more limited predictors [20,29] and in a recent review of ML models for CVD prediction [7]. However, differences in populations, age ranges, and outcome definitions limit such comparisons of discrimination [30]. Aggregating summary measures can obscure important differences in model behaviour across populations with heterogeneous risk profiles [14,31]. For example, a study of adults under 50 who had a myocardial infarction reported that the majority in this group would not have qualified for preventive treatment under guideline thresholds based on the pooled cohort equations, showing that risk algorithms do not perform equally across populations [32].

Although external validation of machine learning models usually leads to some loss of performance [7], the ensemble model maintained relatively stable discrimination across countries. Averaging predicted probabilities from national models reduced the instability seen when single country models were transferred directly to external cohorts. This suggests that a decentralised modelling framework can support a form of knowledge transfer, allowing predictive signals learned from validated national registries in one setting to strengthen prediction in others with different sampling frames or data histories [14].

### Predictors of CVD risk in nationwide registers

Feature importance analyses suggested that patterns of dispensed medications were more informative for future CVD risk than inpatient diagnoses. Dispensed medications may capture comorbidity burden and treatment trajectories more continuously, including outpatient and primary care contexts, whereas inpatient diagnoses mainly reflect more severe clinical episodes [33]. Among the 25 variables retained in the final common model, the established cardiovascular and metabolic pharmacological categories were well represented, including lipid-modifying agents, cardiac vasodilators, beta blockers, and antidiabetic treatments. The total number of unique medications and diagnoses also ranked highly, consistent with the broader literature showing that overall multimorbidity burden is strongly related to cardiovascular risk [34]. However, these predictors should be interpreted as proxies for underlying conditions or treatment pathways rather than as causal determinants of cardiovascular disease risk.

Beyond these established features, several variables not typically included in cardiovascular risk calculators ranked among the most important predictors in the final ensemble model. In particular, medications for inflammatory conditions acting at systemic, topical, and respiratory levels, such as corticosteroids, analgesics, and antihistamines, were among the most influential features, as were medications for mental health disorders. The role of inflammatory processes in CVD has been extensively documented, with a recent scientific statement encouraging the assessment of chronic, low-grade inflammation due to its prognostic significance in assessing CVD risk [35].

Among nervous system medications, antidepressants, anxiolytics, and hypnotics or sedatives ranked high in feature importance. A recent consensus statement by the European Society of Cardiology underscores the bidirectional relationship between mental health and CVD [36]: individuals with mental health conditions often face barriers to self-care and adherence to CVD preventive measures, while the presence of CVD can, conversely, precipitate mental health challenges. Moreover, diverse mechanisms linking inflammation and mental health through stress have been proposed [37]. Future research is therefore needed to understand the complex interactions between mental health, chronic inflammation, and their combined impact on population-level CVD risk.

### Strengths and limitations of this study

The main strength is the inclusion of the full adult populations of three countries and a large national sample of 12 million citizens from the fourth country. The decentralised design allowed analysis of nationwide data while preserving privacy within borders. Furthermore, machine learning allowed us to account for complex risk profiles across age and sex strata that manifested in performance gains among the age groups with the highest burden of CVD.

Several limitations should also be considered. First, although inpatient diagnoses and dispensed medications were recorded comprehensively, we lacked primary care data, laboratory results, and clinical measurements such as body mass index, blood pressure, and lipid concentrations. This likely reduced sensitivity for identifying early risk before pharmacological treatment began and prevented direct comparison with clinical risk scores such as SCORE2 and QRISK3. These limitations are especially relevant for younger populations and for groups with less frequent contact with specialist or inpatient care [38].

Second, we could not incorporate socioeconomic variables because of limited availability across countries. Given that social determinants of health remain among the strongest drivers of health inequalities in CVD [39], the lack of such factors is an important limitation for models intended for public health and a limitation that currently affects established clinical risk scores [40].

Third, our models are sensitive to differences in clinical practice across countries and time. While 3-digit ICD-10 coding was relatively stable, 4-digit coding varied more substantially between countries, which may affect granularity and transportability. In addition, our study period covered 2010-2018 and may not fully reflect current treatment patterns, including the more recent introduction of obesity-related pharmacotherapy. Furthermore, because register data prior to 2010 were unavailable, we could not fully ascertain CVD history predating our observation window. Thus, a subgroup of individuals classified as having an incident CVD event may in fact have experienced a prior event before 2010. Differences in hyperparameter tuning strategies across countries may also have contributed to variability in model performance.

Fourth, a dispensed medication does not necessarily reflect a specific diagnosis because many medications have several indications, which limits the interpretation of medication-based predictors [41]. Furthermore, our data reflect only clinically prescribed and dispensed medications and therefore miss medications that are available over the counter, such as for mild pain management and sleep aids.

Finally, the predictors identified by the model are useful for risk stratification but do not establish causal relationships. The predictive contribution of medications related to mental health or inflammation may partly reflect co-occurring underlying conditions rather than independent effects on CVD risk and likely reflect more severe conditions and miss those not medically diagnosed or treated. Our methodology was not designed to assess the directionality of these effects.

### Implications for policy and the European Health Data Space

This study was conducted as a pilot use case of the European Health Data Space (EHDS) and therefore also highlights both the opportunities and the practical constraints of cross-national registry-based research at this scale [16]. A central constraint was semantic interoperability, that is, whether the same code carries the same clinical meaning across countries. Although all four countries use ICD-10 for diagnoses and the ATC classification for medications, we observed considerable variation in coding and dispensing patterns. Such differences likely reflect diversity in coding conventions and data generation processes rather than epidemiology alone [42–45]. In particular, unspecified diagnosis codes were more common in Denmark and Norway.

The French cohort posed a distinct challenge because, rather than representing the full population, the cohort was drawn from an insurance scheme primarily covering employed individuals. Consequently, the French cohort included a higher proportion of women and had lower mortality than the Nordic cohorts. These differences may partly explain the lower CVD incidence in France and the weaker calibration of the ensemble model in France, where it overestimated risk among individuals with high predicted risk. Moreover, models trained with French data transferred less well to other countries.

To address interoperability challenges and work in a decentralised manner, we used a common data model [18,19]. By sharing analysis pipelines that could be run locally within each secure processing environment, we were able to conduct reproducible cross-national analyses without pooling sensitive individual-level data. This approach addresses legal, ethical, and logistical barriers that have historically limited multinational research with health data [46]. Large cohort sizes nevertheless required substantial computational infrastructure. For the French cohort of nearly 12 million individuals, distributed computing was required for model development. These infrastructure differences led to heterogeneity in model tuning, and the ensemble approach partly mitigated its effect on performance across countries.

### Conclusions

By employing a decentralised machine learning framework across four European countries, we showed that nationwide health registers can be used to estimate 5-year cardiovascular risk at the population scale without compromising individual privacy. Compared with conventional risk tools that rely on risk factors measured at a single time-point, our approach integrates longitudinal histories of dispensed medications and inpatient diagnoses and therefore captures cumulative disease burden more fully. Combining the estimated risk from multiple national models further reduced the loss of performance that occurred when models were transferred across borders. Conducted as a pilot use case for the EHDS, our study demonstrates both the possibilities and the practical challenges of working with multi-country register data, such as differences in coding practices, population coverage and computing infrastructure, and provides a scalable and reproducible framework for population-level risk estimation. Aggregating individual-level risk estimates to the population level could inform the planning of preventive strategies, the forecasting of health-care needs, and the monitoring of prevention programmes.

## Data Availability

Individual-level data cannot be shared by the authors because national legislation and the data permits restrict access to approved researchers within secure processing environments. Interested parties can apply for access to the same data from Statistics Denmark and the Danish Health Data Authority (Denmark), Findata (Finland), the Health Data Hub with authorisation from CNIL (France), and HelseData.no at the Norwegian Institute of Public Health (Norway). The analysis code, the common data model specification, the four final country models and a script to apply them to new data are available at https://github.com/adrigabzu/decentralized-ml-cvd-risk-ehds (archived at Zenodo, https://doi.org/10.5281/zenodo.25462898).

## Acknowledgements

Views and opinions expressed are those of the authors only and do not necessarily reflect those of the European Union or the European Health and Digital Executive Agency (HaDEA). Neither the European Union nor the granting authority can be held responsible for them. Preliminary results of this work were presented at the 18th European Public Health Conference (Helsinki, 12-14 November 2025). We thank Klaus Lindgaard Høyer for critical feedback on early versions of this manuscript and Eva Garcia Alvarez, Enrique Bernal-Delgado and Francisco Estupiñán-Romero for their assistance with the Common Data Model Builder.

## Author contributions

Conceptualization: A.G.Z., R.B.F, A.L.V, J.B., T.V.V., N.H.R., G.D., A.G.

Funding acquisition: N.H.R., J.B., G.D., A.G. Methodology: A.G.Z., R.B.F, A.R, A.L.V, T.V.V., A.K.

Resources: J.B., T.V.V., N.H.R., A.G., M.P., G.D.

Investigation: A.G.Z., R.B.F, A.R., A.L.V

Formal analysis: A.G.Z. (Denmark); R.B.F (Norway); A.R and M.G.A. (France); A.L.V. (Finland)

Data curation: A.G.Z, T.V.V., R.B.F., A.R., M.G.A., A.L.V.

Software: A.G.Z., R.B.F, A.R and A.L.V

Visualization: A.G.Z., R.B.F, A.R and A.L.V

Supervision: N.H.R., A.L.V.

Writing—original draft: A.G.Z., R.B.F, A.R, A.L.V.

Writing—review and editing: A.G.Z., R.B.F, A.R, A.L.V, T.V.V., A.K., J.B., N.H.R., G.D., E.D.A., M.P., C.H., A.G.

## Ethical approval

Ethical and data access approvals were obtained separately in each of the four countries in accordance with national legislation, so the requirements for ethical review and informed consent differed between countries. Owing to the decentralised design of the study, individual-level data never left the country in which they were held. In Finland, the study was conducted under a data permit granted by the Finnish Institute for Health and Welfare (THL/5757/6.02.00/2025). Under Finnish legislation, ethical review and informed consent are not required for register-based studies involving the secondary use of health data. In Norway, the study received ethical approval from the Regional Committee for Medical and Health Research Ethics (REC) South East A (491858), and the data permit was granted by the Norwegian Directorate of eHealth (D-157). In Denmark, the study was approved by the Danish Data Protection Agency through the records of research projects involving personal data at the Faculty of Health and Medical Sciences, University of Copenhagen (record no 514-0729/22-3000). The Danish Data Protection Agency ensures compliance with national and EU legislation. Under Danish law, registry linkage studies do not require ethical approval or informed consent from the Danish National Committee on Health

Research Ethics. In France, the study was approved by the Ethical and Scientific Committee for Research, Studies and Evaluations in Health (Comité Éthique et Scientifique pour les Recherches, les Études et les Évaluations dans le domaine de la Santé, CESREES) on 20 July 2023 (file number 4779785). Access to the French National Health Data System (Système National des Données de Santé, SNDS) was authorised by the French Data Protection Authority (Commission Nationale de l’Informatique et des Libertés, CNIL) on 7 September 2023 (authorisation number 2023-097; application number 923197). Because the study was retrospective and used routinely collected health data, the requirement for individual informed consent was waived in accordance with applicable French regulations.

## Declaration of generative AI use

During the preparation of this work a large language model (Claude Opus 5.5) was used to assist with proofreading of the manuscript and software development. After using this tool, the authors reviewed and edited the content as needed and take full responsibility for the content of the published article.

## References

1 Ferrari AJ, Santomauro DF, Aali A, et al. Global incidence, prevalence, years lived with disability (YLDs), disability-adjusted life-years (DALYs), and healthy life expectancy (HALE) for 371 diseases and injuries in 204 countries and territories and 811 subnational locations, 1990–2021: a systematic analysis for the Global Burden of Disease Study 2021. The Lancet. 2024;403:2133–61. doi: 10.1016/S0140-6736(24)00757-8

2 Townsend N, Kazakiewicz D, Lucy Wright F, et al. Epidemiology of cardiovascular disease in Europe. Nat Rev Cardiol. 2022;19:133–43. doi: 10.1038/s41569-021-00607-3

3 Winkler AS, Brux CM, Carabin H, et al. The Lancet One Health Commission: harnessing our interconnectedness for equitable, sustainable, and healthy socioecological systems. The Lancet. 2025;0. doi: 10.1016/S0140-6736(25)00627-0

4 Barnett K, Mercer SW, Norbury M, et al. Epidemiology of multimorbidity and implications for health care, research, and medical education: a cross-sectional study. The Lancet. 2012;380:37–43. doi: 10.1016/S0140-6736(12)60240-2

5 SCORE2 working group and ESC Cardiovascular risk collaboration. SCORE2 risk prediction algorithms: new models to estimate 10-year risk of cardiovascular disease in Europe. Eur Heart J. 2021;42:2439–54. doi: 10.1093/eurheartj/ehab309

6 Hippisley-Cox J, Coupland C, Brindle P. Development and validation of QRISK3 risk prediction algorithms to estimate future risk of cardiovascular disease: prospective cohort study. BMJ. 2017;357:j2099. doi: 10.1136/bmj.j2099

7 Liu T, Krentz A, Lu L, et al. Machine learning based prediction models for cardiovascular disease risk using electronic health records data: systematic review and meta-analysis. Eur Heart J - Digit Health. 2025;6:7–22. doi: 10.1093/ehjdh/ztae080

8 Daalen KR van, Zhang D, Kaptoge S, et al. Risk estimation for the primary prevention of cardiovascular disease: considerations for appropriate risk prediction model selection. Lancet Glob Health. 2024;12:e1343–58. doi: 10.1016/S2214-109X(24)00210-9

9 Avis SR, Vernon ST, Hagström E, et al. Coronary artery disease in the absence of traditional risk factors: a call for action. Eur Heart J. 2021;42:3822–4. doi: 10.1093/eurheartj/ehab474

10 Goldstein BA, Navar AM, Pencina MJ, et al. Opportunities and challenges in developing risk prediction models with electronic health records data: a systematic review. J Am Med Inform Assoc JAMIA. 2017;24:198–208. doi: 10.1093/jamia/ocw042

11 Barbieri S, Mehta S, Wu B, et al. Predicting cardiovascular risk from national administrative databases using a combined survival analysis and deep learning approach. Int J Epidemiol. 2022;51:931–44. doi: 10.1093/ije/dyab258

12 Li Y, Salimi-Khorshidi G, Rao S, et al. Validation of risk prediction models applied to longitudinal electronic health record data for the prediction of major cardiovascular events in the presence of data shifts. Eur Heart J - Digit Health. 2022;3:535–47. doi: 10.1093/ehjdh/ztac061

13 Rao S, Li Y, Mamouei M, et al. Refined selection of individuals for preventive cardiovascular disease treatment with a transformer-based risk model. Lancet Digit Health. 2025;7. doi: 10.1016/j.landig.2025.03.005

14 Tsai M, Chen K, Chen P. Harnessing Electronic Health Records and Artificial Intelligence for Enhanced Cardiovascular Risk Prediction: A Comprehensive Review. J Am Heart Assoc. 2025;14:e036946. doi: 10.1161/JAHA.124.036946

15 Varga TV. Algorithmic fairness in cardiovascular disease risk prediction: overcoming inequalities. Open Heart. 2023;10. doi: 10.1136/openhrt-2023-002395

16 Ganna A, Carracedo A, Christiansen CF, et al. The European Health Data Space can be a boost for research beyond borders. Nat Med. 2024;1–4. doi: 10.1038/s41591-024-03246-6

17 de Germay S, Conte C, Micallef J, et al. Réalisation d’études pharmacoépidémiologiques à partir du système national des données de santé (SNDS) : application des recommandations dans la pratique. Therapies. 2023;78:691–703. doi: 10.1016/j.therap.2023.01.010

18 Forster RB, Alvarez EG, Zucco AG, et al. User journeys in cross-European secondary use of health data: insights ahead of the European Health Data Space. Eur J Public Health. 2025;35:iii18–24. doi: 10.1093/eurpub/ckaf096

19 cienciadedatosysalud, jgonzalezga. cienciadedatosysalud/cdmb: Common Data Model Builder (cdmb) v1.3.8. 2025.

20 Christensen DM, Phelps M, Gerds T, et al. Prediction of first cardiovascular disease event in 2.9 million individuals using Danish administrative healthcare data: a nationwide, registry-based derivation and validation study. Eur Heart J Open. 2021;1:oeab015. doi: 10.1093/ehjopen/oeab015

21 Hilden J, Gerds TA. A note on the evaluation of novel biomarkers: do not rely on integrated discrimination improvement and net reclassification index. Stat Med. 2014;33:3405–14. doi: 10.1002/sim.5804

22 Kuhn M. Futility Analysis in the Cross-Validation of Machine Learning Models. 2014.

23 Steyerberg EW, Vickers AJ, Cook NR, et al. Assessing the Performance of Prediction Models: A Framework for Traditional and Novel Measures. Epidemiology. 2010;21:128. doi: 10.1097/EDE.0b013e3181c30fb2

24 Riley RD, Ensor J, Snell KIE, et al. Calculating the sample size required for developing a clinical prediction model. BMJ. 2020;368:m441. doi: 10.1136/bmj.m441

25 R Core Team. R: A language and environment for statistical computing. Vienna, Austria 2021.

26 Ke G, Meng Q, Finley T, et al. LightGBM: A Highly Efficient Gradient Boosting Decision Tree. Adv Neural Inf Process Syst. 2017;30.

27 Kuhn M, Wickham H. Tidymodels: a collection of packages for modeling and machine learning using tidyverse principles. 2020.

28 Ensor J. pmsampsize: Sample size for development of a prediction model. 2023.

29 Mehta S, Jackson R, Pylypchuk R, et al. Development and validation of alternative cardiovascular risk prediction equations for population health planning: a routine health data linkage study of 1.7 million New Zealanders. Int J Epidemiol. 2018;47:1571–84. doi: 10.1093/ije/dyy137

30 Pennells L, Kaptoge S, White IR, et al. Assessing Risk Prediction Models Using Individual Participant Data From Multiple Studies. Am J Epidemiol. 2014;179:621–32. doi: 10.1093/aje/kwt298

31 Collins GS, Moons KGM, Dhiman P, et al. TRIPOD+AI statement: updated guidance for reporting clinical prediction models that use regression or machine learning methods. BMJ. 2024;385:e078378. doi: 10.1136/bmj-2023-078378

32 Singh A, Collins BL, Gupta A, et al. Cardiovascular Risk and Statin Eligibility of Young Adults After an MI: Partners YOUNG-MI Registry. J Am Coll Cardiol. 2018;71:292–302. doi: 10.1016/j.jacc.2017.11.007

33 Huber CA, Szucs TD, Rapold R, et al. Identifying patients with chronic conditions using pharmacy data in Switzerland: an updated mapping approach to the classification of medications. BMC Public Health. 2013;13:1030. doi: 10.1186/1471-2458-13-1030

34 Lee KS, Park D-I, Lee J, et al. Relationship between comorbidity and health outcomes in patients with heart failure: a systematic review and meta-analysis. BMC Cardiovasc Disord. 2023;23:498. doi: 10.1186/s12872-023-03527-x

35 Mensah GA, Arnold N, Prabhu SD, et al. Inflammation and Cardiovascular Disease: 2025 ACC Scientific Statement. JACC. 2026;87:1381–404. doi: 10.1016/j.jacc.2025.08.047

36 Bueno H, Deaton C, Farrero M, et al. 2025 ESC Clinical Consensus Statement on mental health and cardiovascular disease: developed under the auspices of the ESC Clinical Practice Guidelines Committee: Developed by the task force on mental health and cardiovascular disease of the European Society of Cardiology (ESC)Endorsed by the European Federation of Psychologists’ Associations AISBL (EFPA), the European Psychiatric Association (EPA), and the International Society of Behavioral Medicine (ISBM). Eur Heart J. 2025;46:4156–225. doi: 10.1093/eurheartj/ehaf191

37 Vaccarino V, Bremner JD. Stress and cardiovascular disease: an update. Nat Rev Cardiol. 2024;21:603–16. doi: 10.1038/s41569-024-01024-y

38 Phelan M, Bhavsar NA, Goldstein BA. Illustrating Informed Presence Bias in Electronic Health Records Data: How Patient Interactions with a Health System Can Impact Inference. eGEMs.; 5:22. doi: 10.5334/egems.243

39 McNeill E, Lindenfeld Z, Mostafa L, et al. Uses of Social Determinants of Health Data to Address Cardiovascular Disease and Health Equity: A Scoping Review. J Am Heart Assoc. 2023;12:e030571. doi: 10.1161/JAHA.123.030571

40 Zhao Y, Wood EP, Mirin N, et al. Social Determinants in Machine Learning Cardiovascular Disease Prediction Models: A Systematic Review. Am J Prev Med. 2021;61:596–605. doi: 10.1016/j.amepre.2021.04.016

41 Sauer CM, Chen L-C, Hyland SL, et al. Leveraging electronic health records for data science: common pitfalls and how to avoid them. Lancet Digit Health. 2022;4:e893–8. doi: 10.1016/S2589-7500(22)00154-6

42 Pajunen P, Koukkunen H, Ketonen M, et al. The validity of the Finnish Hospital Discharge Register and Causes of Death Register data on coronary heart disease. Eur J Prev Cardiol. 2005;12. doi: 10.1097/01.hjr.0000140718.09768.ab

43 Skulstad SM, Igland J, Johannessen A, et al. Validation of maternal reported pregnancy and birth characteristics against the Medical Birth Registry of Norway. PLOS ONE. 2017;12:e0181794. doi: 10.1371/journal.pone.0181794

44 Schmidt M, Schmidt SAJ, Sandegaard JL, et al. The Danish National Patient Registry: a review of content, data quality, and research potential. Clin Epidemiol. 2015;7:449–90. doi: 10.2147/CLEP.S91125

45 Otero Varela L, Doktorchik C, Wiebe N, et al. Exploring the differences in ICD and hospital morbidity data collection features across countries: an international survey. BMC Health Serv Res. 2021;21:308. doi: 10.1186/s12913-021-06302-w

46 Scheibner J, Ienca M, Kechagia S, et al. Data protection and ethics requirements for multisite research with health data: a comparative examination of legislative governance frameworks and the role of data protection technologies. J Law Biosci. 2020;7. doi: 10.1093/jlb/lsaa010

