## Supplementary Tables and Figures for "Decentralised development and evaluation of machine learning models for estimating cardiovascular risk in 23 million individuals using nationwide health registers from four European countries"

#### Supplementary material

#### Contents



Supplementary material ... 1

- Supplementary Table 1. All ICD-10 codes included in the composite outcome definition at 3- and 4-digits ... 2
- Supplementary Table 2. Codes used to define proxy registry-based cardiovascular risk factors ... 4
- Supplementary Table 3. Cardiovascular disease incidence per 1000 person years by sex, age group and country. ... 5
- Supplementary Figure 1. Flow chart ... 6
- Supplementary Figure 2. Feature count by ICD-10 and ATC chapter in each country for GBDT model with all diagnoses and dispensed medications ... 7
- Supplementary Table 4. Hyperparameter search grid and final values for the Gradient Boosted Decision Trees models. ... 8
- Supplementary Figure 3. Calibration plots by sex and age groups for the baseline and final model ... 9
- Supplementary Table 5. Calibration slopes, intercepts and $R^2$ based on observed proportion of cases and predicted risk by the ensemble model across all countries. ... 9
- Supplementary Table 6. Minimum sample size required to develop the 5-year cardiovascular disease risk models in each national cohort. ... 10

### Supplementary Table 1. All ICD-10 codes included in the composite outcome definition at 3- and 4-digits

| ICD-10 code | Code description |
| --- | --- |
| **I20*** | **Angina pectoris** |
| I200* | Unstable angina |
| I201 | Angina pectoris with documented spasm |
| I208* | Other forms of angina pectoris |
| I209* | Angina pectoris, unspecified |
| **I21*** | **Acute myocardial infarction** |
| I210* | Acute transmural myocardial infarction of anterior wall |
| I211* | Acute transmural myocardial infarction of inferior wall |
| I212* | Acute transmural myocardial infarction of other sites |
| I213* | Acute transmural myocardial infarction of unspecified site |
| I214* | Acute subendocardial myocardial infarction |
| I219* | Acute myocardial infarction, unspecified |
| **I22** | **Subsequent myocardial infarction** |
| I220 | Subsequent myocardial infarction of anterior wall |
| I221 | Subsequent myocardial infarction of inferior wall |
| I228 | Subsequent myocardial infarction of other sites |
| I229 | Subsequent myocardial infarction of unspecified site |
| **I23** | **Certain current complications following acute myocardial infarction** |
| I230 | Haemopericardium as current complication following acute myocardial infarction |
| I231 | Atrial septal defect as current complication following acute myocardial infarction |
| I232 | Ventricular septal defect as current complication following acute myocardial infarction |
| I233 | Rupture of cardiac wall without haemopericardium as current complication following acute myocardial infarction |
| I234 | Rupture of chordae tendineae as current complication following acute myocardial infarction |
| I235 | Rupture of papillary muscle as current complication following acute myocardial infarction |
| I236 | Thrombosis of atrium, auricular appendage, and ventricle as current complications following acute myocardial infarction |
| I238 | Other current complications following acute myocardial infarction |
| I24 | Other acute ischaemic heart diseases |
| I240 | Coronary thrombosis not resulting in myocardial infarction |
| I241 | Dressler syndrome |
| I248 | Other forms of acute ischaemic heart disease |
| I249 | Acute ischaemic heart disease, unspecified |
| **I25*** | **Chronic ischaemic heart disease** |
| I250* | Atherosclerotic cardiovascular disease, so described |
| I251* | Atherosclerotic heart disease |
| I252* | Old myocardial infarction |
| I253 | Aneurysm of heart |
| I254 | Coronary artery aneurysm and dissection |

| | |
|---|---|
| I255* | Ischaemic cardiomyopathy |
| I256* | Silent myocardial ischaemia |
| I258* | Other forms of chronic ischaemic heart disease |
| I259* | Chronic ischaemic heart disease, unspecified |
| **I63*** | **Cerebral infarction** |
| I630* | Cerebral infarction due to thrombosis of precerebral arteries |
| I631 | Cerebral infarction due to embolism of precerebral arteries |
| I632* | Cerebral infarction due to unspecified occlusion or stenosis of precerebral arteries |
| I633* | Cerebral infarction due to thrombosis of cerebral arteries |
| I634* | Cerebral infarction due to embolism of cerebral arteries |
| I635* | Cerebral infarction due to unspecified occlusion or stenosis of cerebral arteries |
| I636 | Cerebral infarction due to cerebral venous thrombosis, nonpyogenic |
| I638* | Other cerebral infarction |
| I639* | Cerebral infarction, unspecified |
| **I64*** | **Stroke, not specified as haemorrhage or infarction** |
| I649* | Acute cerebral vascular disease, unspecified |
| * codes included in Figures 3<br>Country specific exclusions:<br>Finland: I2190, I2197, I2290, I2297, I636; Norway: I636, Z50 code included; France: I636 | |

### Supplementary Table 2. Codes used to define proxy registry-based cardiovascular risk factors

| Proxy risk factor | ICD-10 Codes | ATC Codes |
| --- | --- | --- |
| Lipid-lowering medication | | C10 |
| Glucose-lowering medications | | A10 |
| Blood pressure-lowering medications | | C02B, C02C, C02D, C02L, C03, C07, C08, C09 |
| Anti-thrombotics | | B01AA03, B01AC04, N02BA01 |
| Smoking cessation drugs or COPD | J44 | N07BA, R03AC18, R03AL03, R03AL04, R03AL05, R03AL06, R03AL07, R03AL08, R03AL09, R03AL11 |

### Supplementary Table 3. Cardiovascular disease incidence per 1000 person years by sex, age group and country.

| Sex | Age | Denmark | Finland | France | Norway |
|---|---|---|---|---|---|
| **Female** | **18-29** | 0.23 | 0.12 | 0.12 | 0.14 |
| | **30-39** | 0.87 | 0.39 | 0.45 | 0.63 |
| | **40-49** | 2.63 | 1.37 | 1.36 | 2.14 |
| | **50-59** | 5.5 | 3.87 | 2.82 | 5.6 |
| | **60-69** | 10.7 | 10.5 | 5.51 | 13.3 |
| | **70-79** | 24.9 | 33.7 | 11.4 | 32.5 |
| | **80-85** | 43.6 | 73.8 | 16.9 | 61.8 |
| **Male** | **18-29** | 0.3 | 0.18 | 0.21 | 0.26 |
| | **30-39** | 1.52 | 1.03 | 1.24 | 1.62 |
| | **40-49** | 5.29 | 4.38 | 4.51 | 6.22 |
| | **50-59** | 12.3 | 12.2 | 10.2 | 15.7 |
| | **60-69** | 22.3 | 26.3 | 16.5 | 30.4 |
| | **70-79** | 42.2 | 59.9 | 23.2 | 58.7 |
| | **80-85** | 66.1 | 110 | 26.2 | 94.1 |

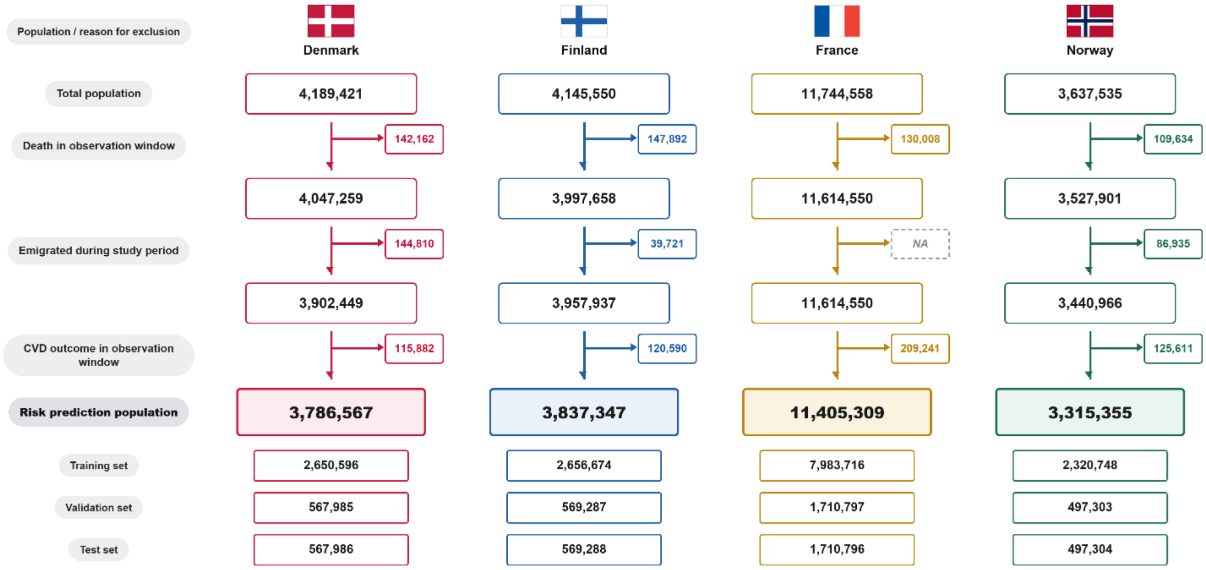


#### Supplementary Figure 1. Flow chart

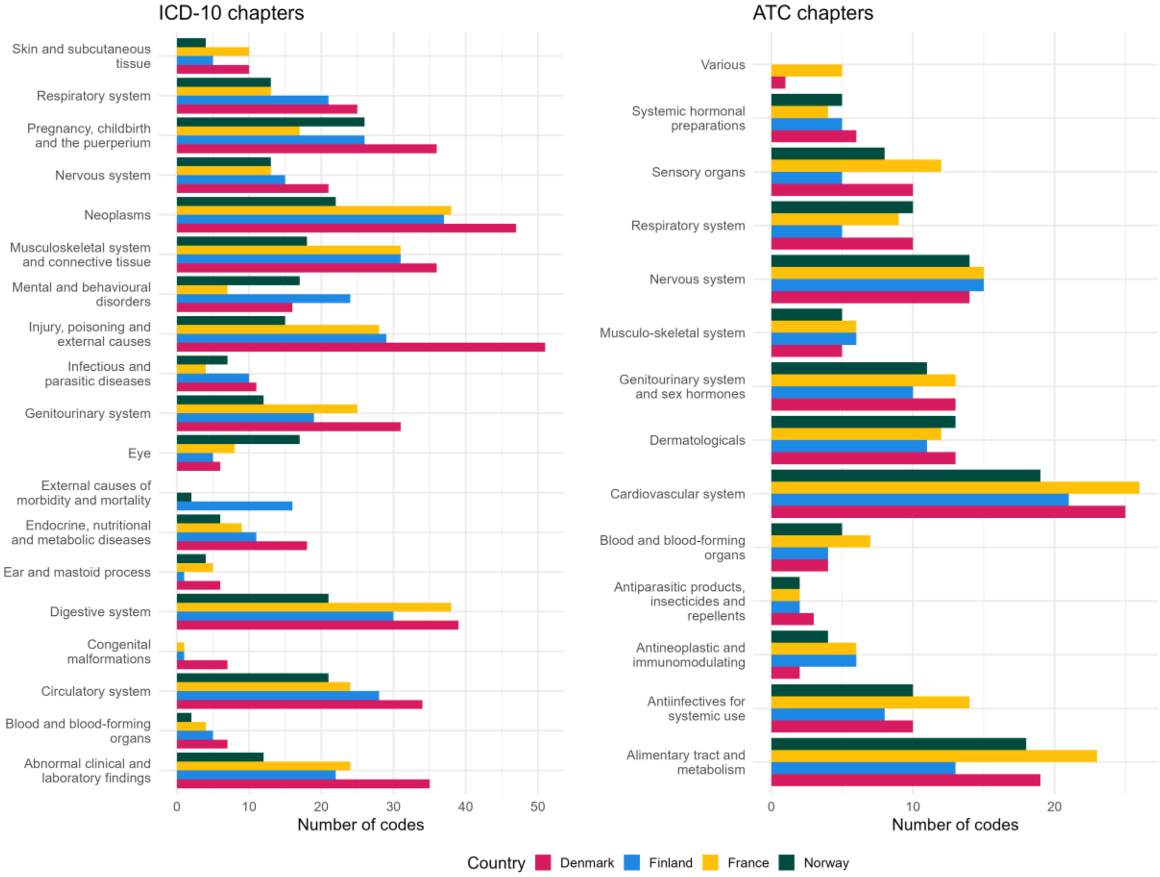


**Supplementary Figure 2. Feature count by ICD-10 and ATC chapter in each country for GBDT model with all diagnoses and dispensed medications**

| Hyperparameter | Description | Values Evaluated | Tuned | Optimal (France) | Optimal (Denmark, Norway & Finland) |
| --- | --- | --- | --- | --- | --- |
| trees | Number of boosting iterations | 100, 500, 1000 | Yes | 1000 | 500 |
| tree_depth | Maximum depth of each tree | 4, 5, 6, 7, 8 | Yes | 6 | 7 |
| learn_rate | Step size shrinkage applied to each tree's contribution | 0.05, 0.10, 0.25 | Yes | 0.25 | 0.05 |
| stop_iter | Number of iterations without improvement before early stopping | 100, 500, 1000 | Yes | 100 | 100 |
| mtry | Proportion of predictors sampled at each split | 1.0 (all predictors) | No | — | — |
| min_n | Minimum number of observations required in a terminal node | 20 | No | — | — |

**Supplementary Table 4. Hyperparameter search grid and final values for the Gradient Boosted Decision Trees models.**

Models were implemented using the LightGBM engine (gbdt boosting type, binary classification) via the tidymodels framework. Hyperparameter tuning was conducted using the racing with ANOVA method (tune_race_anova), evaluating an initial full factorial grid across cross-validation folds. After a burn-in period of 2 folds, underperforming hyperparameter configurations were progressively eliminated based on Brier score using ANOVA significance testing, retaining only competitive candidates for evaluation on subsequent folds. mtry and min_n were fixed a priori and not included in the search grid. Optimal values were selected based on minimisation of Brier score.

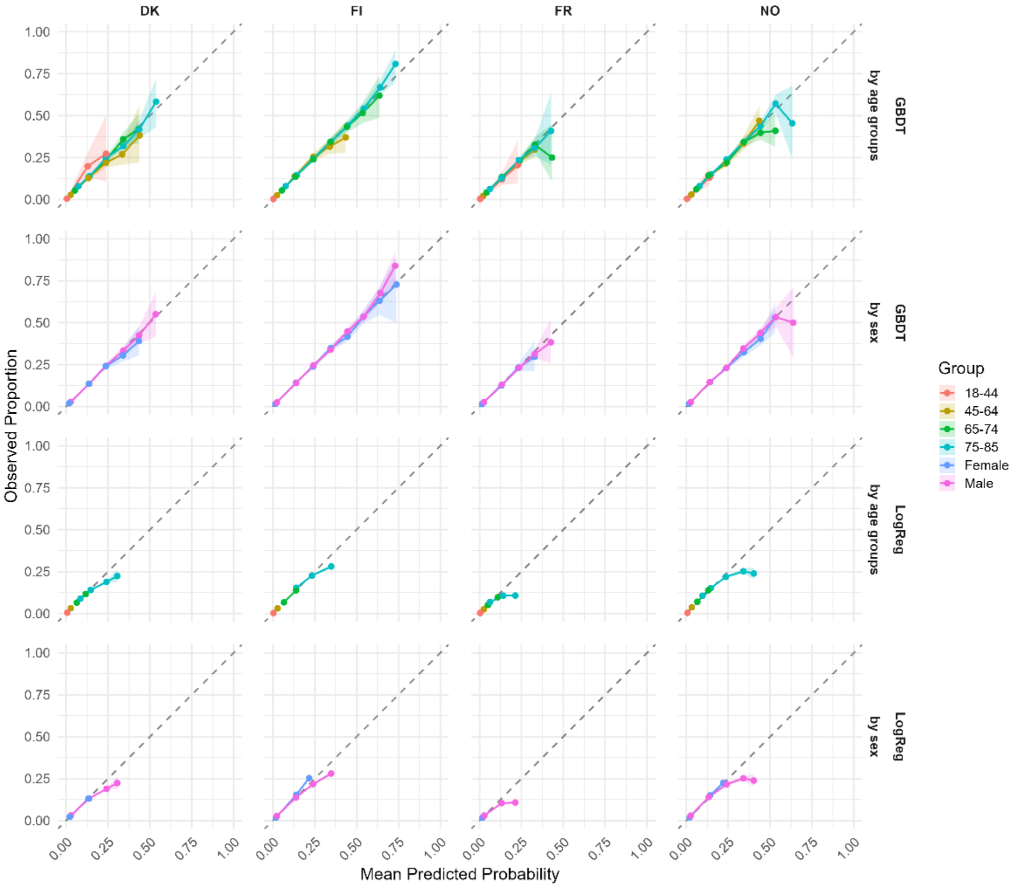


**Supplementary Figure 3. Calibration plots by sex and age groups for the baseline and final model**

| Country | Intercept | Slope | $R^2$ |
| --- | --- | --- | --- |
| **Denmark** | 0.002 | 0.965 | 0.999 |
| **Finland** | -0.007 | 1.365 | 0.994 |
| **France** | 0.003 | 0.536 | 0.991 |
| **Norway** | -0.001 | 1.276 | 0.999 |

**Supplementary Table 5. Calibration slopes, intercepts and $R^2$ based on observed proportion of cases and predicted risk by the ensemble model across all countries.**

| Country | Cohort size | Target C-statistic | 5-year outcome proportion (%) | Cox-Snell $R^2$ | Minimum sample size required | Minimum events required | EPP |
|---|---|---|---|---|---|---|---|
| **Denmark** | 4,189,421 | 0.829 | 4.15 | 0.0656 | 3,304 | 137 | 5.49 |
| **Finland** | 4,145,550 | 0.868 | 4.83 | 0.0992 | 2,141 | 103 | 4.14 |
| **France** | 11,744,558 | 0.833 | 2.48 | 0.0424 | 5,181 | 128 | 5.14 |
| **Norway** | 3,637,535 | 0.856 | 4.84 | 0.0913 | 2,338 | 113 | 4.53 |

**Supplementary Table 6. Minimum sample size required to develop the 5-year cardiovascular disease risk models in each national cohort.**

For sample size calculations we indicated 25 candidate predictor parameters, a uniform shrinkage factor of 0.90, and a maximum absolute difference of 0.05 between the apparent and adjusted Cox-Snell $R^2$. The 5-year outcome proportion was derived from the country-specific crude incidence rate as $\varphi = 1 - \exp(-\text{rate} \times 5)$. The target C-statistic corresponds to the ROC-AUC of the final 25-predictor gradient boosted decision tree model (Table 2). EPP = events per predictor parameter.
